# The Johns Hopkins Research Enclave for Analyzing Clinical Health Data (REACH): A Governed Electronic Health Record Resource for Reproducible Clinical Research

**DOI:** 10.64898/2026.12.21.26371131

**Authors:** Robert B. Barrett, Marjan Davoodi, Star Liu, Woo Yeon Park, Brooke Wiegel, Benjamin Martin, Sai Manasa Kalyanam, Stuart C. Ray, Gail Daumit, Deanna Hanisch, Valerie Smothers, Srinivasan Yegnasubramanian, Christopher G. Chute, Khyzer B. Aziz

**Author notes:** Authors contributed equally (Robert B. Barrett, Marjan Davoodi). **CORRESPONDING AUTHOR**: Khyzer B. Aziz, Christopher G. Chute, Srinivasan Yegnasubramanian Johns Hopkins University 600 North Wolfe Street – Billings 312 Baltimore, MD 21287.

## Abstract

**Objectives:** To describe the Johns Hopkins Research Enclave for Analyzing Clinical Health Data (REACH), a governed, multimodal, deidentified electronic health record (EHR) research resource designed to support reproducible research within an academic medical center (AMC).

**Materials and Methods:** REACH integrates 11 years of longitudinal EHR data from six Johns Hopkins Health System hospitals and 40 practice sites in a secure enclave. Multimodal structured and unstructured data, including tabular, note, and imaging data are extracted from corresponding source data warehouses (e.g. Epic Clarity, Vendor Neutral Archive) into derived tables. Data are additionally transformed into an Observational Medical Outcomes Partnership (OMOP) common data model (CDM). Deidentification used re-identification risk measures and natural language processing (NLP) based PHI redaction. Access is governed through technical controls and administrative oversight.

**Results:** As of November 2026, REACH includes 8.4 million unique patients, 324 million encounters, 381 million clinical notes, and >1 billion records spanning 2015–2026. Available domains include demographics, encounters, diagnoses, procedures, medications, laboratory results, vitals, and clinical notes.

**Discussion:** REACH addresses barriers to EHR research in AMCs by pairing a governed enclave with dual representations (derived and OMOP CDM). By documenting provenance, deidentification, data composition, and validation, this manuscript provides a reference for REACH users to cite in future work.

**Conclusion:** REACH provides governed access to longitudinal EHR data in two complementary representations: derived tables preserving EHR fidelity and an OMOP CDM supporting standardized analytics. Investigators using REACH should cite this manuscript and REACH data resource directly, as well as the representation(s) used, the data coverage window, and modalities included.

**Lay Summary:** Electronic health records contain large amounts of information supporting health research, but these data are often difficult to access, organize, and use while protecting patient privacy. We describe the Johns Hopkins Research Enclave for Analyzing Clinical Health Data (REACH), a secure research system that provides researchers with access to health data from the Johns Hopkins Health System. REACH includes health information on millions of patients over time, including diagnoses, medications, laboratory results, vitals, and visit notes. JHU researchers can use that data directly, or in a format shared by other institutions the Observational Medical Outcomes Partnership common data model. REACH combines technical guardrails with institutional policy, privacy protections, and quality improvement processes. By describing the design, governance, data organization, and early implementation of REACH, this article provides a reference for researchers using the resource and a potential model for other institutions’ clinical data research that is safe to use.

**Objectives:** This study had two objectives. First, we sought to describe the architecture, provenance, data representations, governance, and validation processes of the Johns Hopkins Research Enclave for Analyzing Clinical Health Data (REACH), presenting it as a citable reference for JHU investigators, collaborators, and implementing institutions. Second, we sought to characterize its early institutional implementation and describe design principles that may inform future developments of health record research environments.

## Background and Significance

Electronic health records (EHRs) are now the primary record of care in academic medical centers (AMCs). They are also, increasingly, one of the few instruments large enough to address questions that clinical trials alone cannot answer: questions about rare events, heterogeneous treatment effects, care delivery, diagnostic delay, and the uneven geography of health. Real-world data derived from the EHR reflects practice-generated outcomes that may serve as a more pragmatic source of evidence for treatment effectiveness, rather than efficacy measurements observed under ideal conditions through randomized controlled trials.^1,2^ Yet, the EHR was not built for research. It was built for care, billing, communication, documentation, and compliance. The result is a familiar paradox for observational researchers - data are abundant, but reliable, reproducible, and ethically governed research data remains a scare resource.^3^ As highlighted by widely used EHR research resources such as Medical Information Mart for Intensive Care (MIMIC-IV) and Stanford Data Science Resources, transforming routine clinical data into a usable research asset requires intentional design across acquisition, transformation, deidentification, and ongoing validation.^4,5^

At many AMCs, researchers face a series of predictable obstacles: long timelines to obtain analytic-ready data, inconsistent data representations across projects, and limited access to scalable compute in compliant environments.^5–10^ At Johns Hopkins University School of Medicine, inHealth Precision Medicine Analytics Platform (PMAP) has been the central resource for researchers to gain access to clinical data and computing resources to conduct their biomedical research.^11^ By design, PMAP data governance was distributed to each project team, called a Precision Medicine Center of Excellence (PMCOE), with a focus on advancing research within a specific medical domain. The school recognized the greater need to expand this service institution-wide at Johns Hopkins University. To expand the capacity and tighten the governance of clinical data, Johns Hopkins built the Research Enclave for Analyzing Clinical Health Data (REACH), a governed, HIPAA-compliant analytics enclave that delivers deidentified longitudinal EHR data, composed of structured (e.g. tabular clinical data, metadata) and unstructured (e.g. notes, clinical reports) information, both in two complementary representations - high-fidelity PMAP-derived tables and a standardized OMOP CDM instance - alongside shared tooling and documentation. This resource is supported through governed access pathways, repeatable release processes, documented data structures, and shared analytic tooling.

In an era when artificial intelligence and real-world evidence (RWE) are asking more of clinical data than ever before, the central question is not whether health systems can accumulate data, but whether we can organize those data in a way that is transparent about uncertainty, centered on privacy, inclusive, and useful for improving health. Producing a dataset that is useful necessitates that it has, by design, incorporated elements of trust through data quality – providing sufficient guardrails to both protect patient confidentiality and reduce existing data biases, improving transparency for known limitations, and comprehensively involving channels for which errors may be identified and addressed.^12–14^ Failures in any of these modes reduces the inherent usefulness of a dataset, and consequently the secondary objectives achieved through a dataset’s use (e.g. evidence generation, education, quality improvement). Thus, this manuscript serves two purposes for an informatics audience. First, it provides a citable technical description of the REACH, including its provenance, deidentification, representations, and validation, to help future investigators report REACH appropriately in Methods sections. Second, it offers a practical blueprint for AMCs seeking to improve EHR research accessibility and throughput without compromising patient safety, confidentiality, and integrity of research.

Figure 1 illustrates the REACH Integration Hub, showing how societal/human components (left column) and technical/data components (right column) feed a central data pipeline that supports a high-fidelity, deidentified EHR research resource. The pipeline produces Epic-derived and OMOP-standardized data and underpins a research life cycle that supports evidence generation and continuous learning.

**Figure 1.**
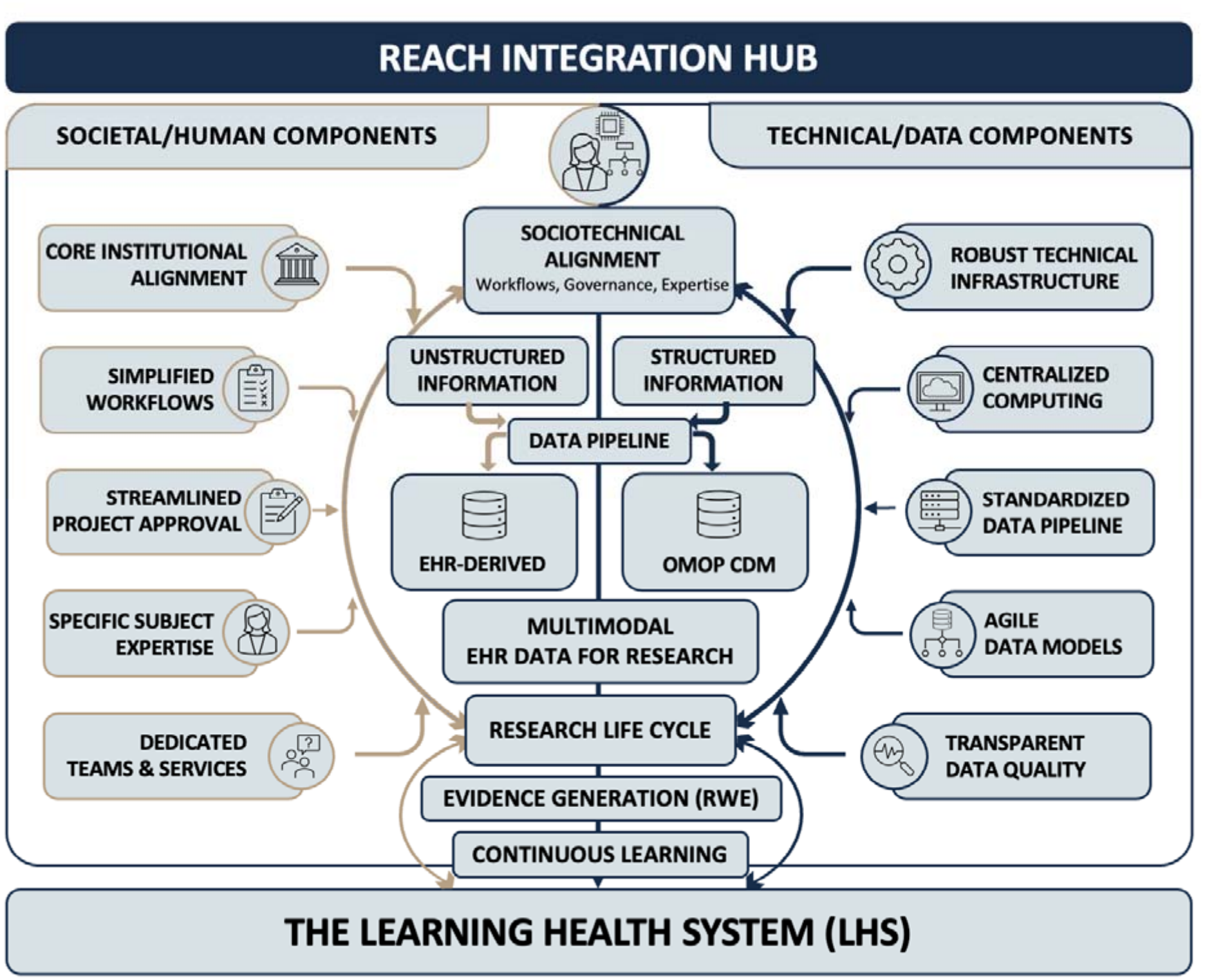
REACH Integration Hub conceptual framework. Human and institutional components are integrated with technical infrastructure to support transformation of structured and unstructured EHR data into EHR-derived and OMOP CDM representations. These components feed toward the foundation of a learning health system.

## Methods

### Setting and data sources

REACH is derived from EHR systems across the Johns Hopkins Health System (JHHS), spanning six hospitals and 40 practice sites: The Johns Hopkins Hospital, Johns Hopkins Bayview Medical Center, Johns Hopkins Howard County Medical Center,

Sibley Memorial Hospital, Suburban Hospital, and Johns Hopkins All Children’s Hospital. JHHS migrated to Epic in 2016; accordingly, data are most complete from 2016 onward, while earlier years contain sparser historical and backfilled records. Most source data are generated during routine clinical care and archived in Epic (Clarity). Creation of the REACH resource is governed under Johns Hopkins SOM IRB #IRB00345054.

### Secure enclave and compute environment

REACH operates in a HIPAA and NIST 800 171 compliant secure enclave with identity-based access, audit logging, and restricted egress.^15^ Data are hosted in Azure Databricks and accessed through a Johns Hopkins Research IT-managed virtual desktop, within a controlled virtual network. Azure Databricks supports common research workflows (SQL, Jupyter notebooks, scheduled jobs); for compute-intensive workloads, Johns Hopkins high-performance computing environments can be used within the same security boundary when approved.

Plans for the creation and governance of JHU REACH, including the procedures for de-identification of data, the process for review of projects using REACH data, and requirements for access to REACH, were submitted to and approved by the JHM IRB.

The REACH team also engaged in discussions with the Johns Hopkins Institute for Clinical and Translational Research Community Research Advisory Council to communicate about the project, receive feedback on community engagement, with an intention to build trust through transparency.

The enclave model reflects a simple principle - patient-level data should not need to travel in order for science to advance. Investigators work where the data are protected; only aggregate, non-identifying outputs leave through approved pathways. This architecture is intended to support a broad community of clinical investigators, trainees, informaticians, data scientists, and methodologists while preserving institutional accountability for access, audit, and egress.

### Data Transformation and Standardized Vocabulary Mapping

Source data are extracted into curated, research-oriented PMAP-derived tables. These tables preserve key elements of native EHR structures, including encounters and Admission-Discharge-Transfer (ADT) events, orders, administrations, results, notes, and reference metadata, while reducing operational complexity. PMAP-derived tables are then transformed into an institutional OMOP CDM instance to enable standardized analytics and use of OHDSI tooling (Figure 2).

**Figure 2.**
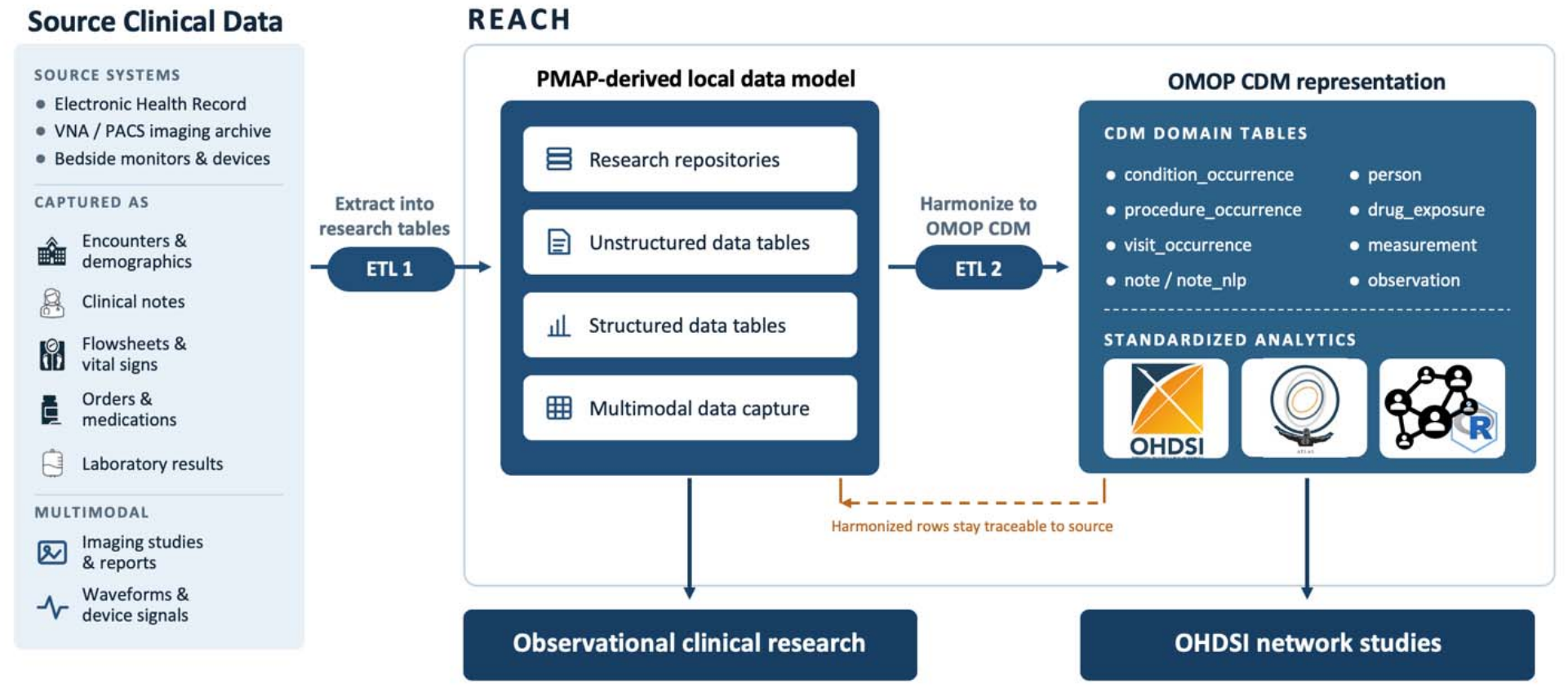
ETL from source clinical data to analysis-ready datasets in REACH. Data from source systems is extracted into research tables that preserve the local data model and source-level detail (ETL 1), then harmonized to the OMOP CDM using only the mappings required for conformance (ETL 2). The rounded boundary encloses the REACH datasets. *Abbreviations:* ETL, extract-transform-load; OMOP CDM, Observational Medical Outcomes Partnership common data model; PMAP, Precision Medicine Analytics Platform.

In REACH, the OMOP CDM representation is used to enable portable cohort definitions and standardized analyses while maintaining PMAP-derived tables for questions that require high-fidelity access to local EHR structures.^16^ REACH transformation aims to minimize unnecessary processing by avoiding redundant or lossy data transformations, applying only the domain-specific mappings required for OMOP conformance, and preserving source-level detail in the PMAP tables for downstream analyses. This approach reduces processing time and preserves analytic flexibility and traceability while producing a relational structure suitable for analysis.

### Deidentification

REACH deidentification conforms with Expert Determination under the HIPAA Privacy Rule.^17^ An independent review team conducts a formal re-identification risk assessment and determines whether the overall risk is sufficiently low in light of the anticipated recipients, controls, and data environment. Quantitative measures include k-anonymity, l-diversity, and t-closeness. Deidentified data are accessed only within the secure enclave. REACH also depends on contextual controls: access is restricted to approved users, analyses occur within the secure enclave, and egress is limited to aggregate, non-identifying outputs.

Several modifications were implemented for establishing de-identification of the dataset through ETL. For structured data, dates are shifted by a random per-patient offset, within 30 days, to preserve within-patient temporal relationships and secular trends (e.g. seasonality) while removing absolute dates. Direct identifiers and sub-state geography are obfuscated ZIP codes are truncated, and low-population ZIP codes are excluded per policy. Pre-computed SDoH measures, including those derived from available census data, are provided as supplementary information to balance geographical information loss. Patients, encounters, and providers are assigned consistent masked identifiers to enable linkage across domains and, when appropriate, across releases.

Free text fields and clinical notes are processed through an NLP-based PHI redaction pipeline. Automated deidentification of clinical text remains a demanding task, and contemporary reviews emphasize both its promise and its limitations, particularly for heterogeneous note types and institution-specific identifiers.^18^ Enterprise-scale implementations show that scalable note deidentification is feasible when automated methods are paired with verification and adjudication workflows.^19^ To further reduce re-identification risk, select records are excluded in accordance with the Expert Determination assessment and institutional policy, including AHRQ designated never events (e.g. wrong-limb surgery that should never happen), infrequent observations (<10 occurrences), and selected sensitive note types (including psychiatric and substance use disorder notes). Exclusions are documented for users and should be considered when designing studies of rare conditions or behavioral health. Moreover, project review triggers referral of principal investigators to the IRB when the population of interest is noted to involve higher re-identification risk (e.g. rare diseases).

### Technical Validation

REACH quality control follows an integrity, consistency, and deidentification validation pattern informed by prior citable EHR resources such as MIMIC-IV.^4^ Integrity checks verify relational structure and reference mappings, including whether clinical-domain tables reference valid patient and encounter records and whether mapped codes resolve to the expected reference tables. Consistency checks assess expected clinical signals and stability across releases, including row counts, missingness, inpatient diagnoses, vital-sign capture, and abrupt shifts in domain-level volume. Deidentification checks confirm that restricted identifiers are absent, date shifting has been applied as specified, and free-text outputs have undergone PHI redaction.

For OMOP-mapped releases, REACH additionally uses the OHDSI Data Quality Dashboard, which operationalizes conformance, completeness, and plausibility checks for OMOP CDM instances.^14^ Release-specific quality summaries and known-issues logs are distributed to authorized users.

The full REACH de-identification process cannot be publicly released because it includes procedures performed by an honest broker on identifiable patient data before de-identification. Nonetheless, REACH is produced using version-controlled code, issue tracking, auditable execution logs, data dictionaries, ETL specifications, and release artifacts distributed to authorized Johns Hopkins users. An interdisciplinary team of clinicians, informaticians, data engineers, privacy experts, and research IT professionals evaluate the resource during development, review code, and track issues through an internal ticketing process for parallel construction.

### Result Generation and Data Sharing

Teams may create temporary views, analytic datasets, and derived tables within approved Databricks workspaces. Only aggregate, non-identifying outputs may be exported through approved pathways. Patient-level data sharing and record linkage outside the enclave are not permissible for REACH users as per institutional policy.

This model is intended to promote sharing of data, code, and definitions among researchers while preventing leakage of sensitive information. This is achievable through a core principle that secure data use should be easy: when workflows are streamlined and standardized, users are less likely to create workarounds or move data outside governed environments.^20^ Investigators can reuse definitions, queries, notebooks, and derived features inside the enclave through integrated and low-complexity software suites without encouraging migration of patient-level data beyond the governed boundary. In practice, this approach supports shared science while reducing the proliferation of uncontrolled extracts.

### Operational Evaluation

To evaluate the operational impact of the REACH access framework, we prospectively tracked program-level implementation outcomes over a defined reporting period using an operational dashboard. Adoption was measured by the total number of access requests submitted, approved projects, and distinct users onboarded. Process efficiency was measured as time to overall outcome, defined as the mean number of days from request submission to final determination (approval or closure). Approval rate was calculated as the proportion of submitted requests that resulted in approval. These metrics were selected to characterize the reach and efficiency of the access pipeline without disclosing patient-level data or sensitive project details.

## Results

### Dataset Description

As of November 2026, REACH includes 11 years of longitudinal data (2015–2026) and 8.4 million unique patients. Of these patients, 3,916,070 are male (46.6%), 4,448,423 female patients (52.9%), and 39,798 patients (0.5%) have other or unknown sex designation. Insurance coverage is predominantly private or other insurance (60.0%), with Medicare covering 29.4% and Medicaid covering 10.5% of encounters. In total, there are over 324 million encounters and 381 million clinical notes.

REACH supports longitudinal analyses by preserving linkable deidentified patient identifiers across encounters, clinical domains, and data releases (Table 1, Supplementary Table 1). In the November 2026 release, after excluding historic encounters, 3,595,638 patients (42.9%) had more than one year of observable follow-up, 1,886,367 (22.5%) had more than five years, and 465,070 (5.6%) had more than ten years. Median observable follow-up was 0.1 years (IQR, 0.0-4.6), reflecting both long-term engagement with the health system and episodic care patterns common in EHR-derived datasets.

**Table 1.** Longitudinal Follow-Up Duration in REACH (n = 8,379,015)

| **Follow-Up Duration** | **N (%)** |
|---|---|
| > 1 year | 3,595,638 (42.9%) |
| > 5 years | 1,886,367 (22.5%) |
| > 10 years | 465,070 (5.6%) |
| Median (IQR), years | 0.1 years (0.0-4.6) |

### Data records

REACH is distributed as a set of relational tables within the secure enclave. Similar to the modular organization described for MIMIC-IV (e.g., grouping tables by provenance and intended linkage), REACH data are provided in two complementary representations: (1) **PMAP-derived tables** that preserve native EHR structures and workflows and (2) an **OMOP CDM** instance that supports standardized analytics and use of OHDSI tooling. These datasets aim to cover core clinical domains observed in regular observational studies (Table 2).

**Table 2.** Data Modalities Available in the PMAP-Derived Dataset.

| **Data Modality** | **Description** |
|---|---|
| Patient Demographics | Age, sex, race/ethnicity, insurance type, and admission/discharge dates |
| Vital Signs | Blood pressure, respiratory rate, temperature, and oxygen saturation recorded at varying frequencies by care setting |
| Laboratory Results | Numeric values from common panels including complete blood count, comprehensive metabolic panel, coagulation studies |
| Microbiology | Cultures, organism identification, antimicrobial susceptibility, and molecular pathogen testing |
| Billing Codes | ICD-10 diagnosis codes and CPT procedure codes |
| Medication Records | Drug orders and administrations including drug name, dosage, route, and timing |
| Clinical Notes | Free-text clinical documentation across 90 distinct note types, including progress notes, discharge summaries, history and physical examinations, and procedure notes |
| Radiology Reports | Free-text imaging interpretations |
| Pathology Reports | Free-text surgical pathology and cytology findings (3.9 million documents) |

PMAP-derived tables are organized around common EHR workflows (e.g., patient/encounter tracking, diagnoses/problem lists, orders and results, medication orders and administrations, laboratory results and microbiology, vital signs and flowsheets, imaging and pathology narratives, reference tables) (Table 3). The OMOP CDM representation organizes these same underlying data into standardized domains (e.g., person, visit, condition, procedure, drug, measurement, observation, device) and ontologies (e.g. mapping ICD10-CM codes to SNOMED).

**Table 3.** Summary of Data Domains and Table Architecture in REACH PMAP-Derived Tables.

| **Domain** | **Included Tables** |
|---|---|
| Clinical Other | allergies, blood_admin, cardiology_echo_procedures, cardiology_echo_results, code_status, ecg_results, immunizations, lda_data, surgical_history, treatment_plan, treatment_plan_orders |
| Laboratory Results | ab_results, lab_synoptic_results, order_proc_results_all, order_proc_metadata |
| Microbiology | micro_sensitivities, infections |
| Medications | med_admin, med_admin_all, med_orders, medorder_components, pat_enc_curr_meds, pat_enc_curr_meds_all, clarity_medication, rxnorm_codes |
| Demographics & Social | epic_patient, social_history_changes, family_history, geocode_patient, geocode_patient_visit, geocode_census_variables |
| Diagnoses | encounter_dx, hosp_admit_dx, emr_diagnosis_info, elixhauser_comorbidity, edgicd, problem_list, medical_hx, medical_hx_summary |
| Procedures & Surgery | epic_surgeries, hosp_billing_px, profee_billing_px, image_procedures |
| Providers & Reference | epic_provider, clarity_dep, clarity_eap, concept_category_list |
| Encounters & ADT | epic_all_encounters, adt_location_history, adt_orders, episode |
| Vitals and Flowsheets | epic_vitals, flowsheet_data, ip_io_daily_totals, adult_rtassessment |
| Questionnaires & Forms | epic_questionnaires, order_questionnaires, order_questionnaires_all, smartform_data, smartform_elements |
| Coverage & Billing | coverage_all, encounter_coverage, hosp_billing_dx |
| Clinical Notes | epic_notes_metadata, pathology_text, ptnotes_text, radiology_text |

REACH maps selected domains to standard vocabularies to support portable analyses (e.g., laboratory tests to LOINC, medications to RxNorm, and conditions/procedures to standard clinical concepts where standard mappings exist). Because some EHR elements (e.g., flowsheet rows, smart data elements, and specialty-specific structures) do not have standard vocabulary representations, OMOP coverage is intentionally selective and is expanded iteratively based on feasibility and user demand; mapping scope and known limitations are documented in release materials available to authorized users. In total, more than 1 billion data rows are mapped across these domains.

In practice, investigators use OMOP for portable cohort definition and standardized analyses, and PMAP-derived tables when analyses require high-fidelity access to EHR-specific structures or specialty workflows not yet represented in OMOP. Records are linkable across tables using consistent deidentified masked identifiers for patients, encounters, and (where applicable) providers. These masked identifiers enable joining across domains such as diagnoses, procedures, medications, laboratory results, flowsheets/vitals, imaging reports, and clinical notes.

### Implementation Outcomes

As summarized in Table 4, REACH demonstrated early adoption across the institution during the operational reporting period from February 2026 to November 2026. During this period, REACH received 323 submitted access requests, of which 247 were approved, corresponding to a 76% approval rate. This comprised 181 distinct project submitters, with 620 distinct users included across projects. The mean time to overall outcome was 2.7 days from request submission to final determination.

**Table 4.** Implementation outcomes.

| **Metric** | **Q1** | **Q2** | **Q3** | **Overall** |
|---|---|---|---|---|
| Dates | Feb 5 – May 4 | May 5 – Aug 4 | Aug 5 – Nov 4 | Feb 5 – Nov 10 |
| Requests submitted | 94 | 88 | 133 | 323 |
| Requests approved | 67 | 69 | 107 | 247 |
| Approval Rate | 71% | 78% | 80% | 76% |
| IRB referral rate | 28% | 11% | 12% | 17% |
| Mean days to outcome | 4.8 | 2.4 | 1.9 | 2.8 |
| New Distinct Users | 234 | 152 | 224 | 620 |
| New Distinct Submitters | 79 | 50 | 48 | 181 |

### Usage Notes

#### Access

REACH is a controlled access resource. Investigators, trainees, and staff must complete required privacy and security training and submit a project intake with a data-use attestation. Access is provisioned inside a secure enclave with audit logging and strict egress controls. Users must not attempt re-identification and must follow institutional policies for reporting potential privacy issues or deidentification concerns.

#### Derived tables and shared analytics

Within the enclave, teams commonly create derived cohorts and analysis-ready tables, including phenotype definitions, medication exposure summaries, laboratory trajectories, and NLP-derived features. To reduce duplicated effort and improve reproducibility, REACH supports reuse of centrally maintained reference mappings (e.g., vocabulary crosswalks) and encourages projects to share reusable extraction scripts and cohort logic with other authorized users. A practical analogue to the MIMIC “code repository” is an internal, access-controlled repository (or catalog) that houses: cohort definitions, reusable SQL/Jupyter notebook templates, and validated feature-extraction code tied to a specific dataset release.

#### Reproducibility

Analyses that are sensitive to secular trends should describe how date shifting and time anchoring were handled and, where relevant, report results by calendar-era bins (e.g., pre-/post-policy changes) using the dataset’s supported anchoring approach.

## Discussion

REACH is intended to reduce barriers to EHR-based research by combining deidentified longitudinal clinical data with secure, scalable computing and institution-wide governance. REACH supports a wide range of downstream uses across Johns Hopkins University schools, including observational research, quality improvement, education, and method development. As with any EHR-derived resource, analyses should account for clinical workflow effects, missingness, and the deidentification transformations described in this paper. This combination is intended to make EHR-based research faster, but also more honest about its assumptions and more explicit about its limits.

The design of REACH reflects a practical conviction: Data access and data protection need not be opposing commitments. When patient-level data remain in a secure enclave, when users are trained and accountable, when egress is controlled, and when releases are documented and validated, an institution can broaden scientific access and collaboration while strengthening the terms of stewardship. This is especially important in an academic medical center, where the obligations to patients, learners, investigators, and the public are inseparable. In observational research, delays in data access, preparation, and analysis have historically been key bottlenecks.^21–25^ REACH addresses these bottlenecks by pairing robust deidentification with risk-tiered governance, enabling rapid access for low-risk projects while routing higher-risk work for additional oversight.

### Johns Hopkins’ Experience: A Practical Blueprint for Other Academic Medical Centers

REACH’s design follows the common data lifecycle - acquisition, transformation, deidentification, and ongoing technical validation - while adapting these steps to an institutional, controlled-access model. REACH also recognizes that no single data representation can serve all scientific questions. The PMAP-derived tables preserve local EHR fidelity and allow investigators to study workflows, flowsheets, speciality-specific content, and Epic derived structures that may not be fully represented in standardized vocabularies. The OMOP CDM instance supports portable cohort definitions, standardized analytics, and future network studies, building on a common-data-model tradition that has matured over more than a decade.^26^ The value of the dual-format model is not that it removes tradeoffs. It lets investigators see and choose them.

For other AMCs, the most transferable lesson is the operating model. A durable EHR research resource requires governance aligned with institutional risk, an enclave that supports real analytic work, a release pipeline that treats documentation, validation and reproducibility as deliverables, and a user community that can share code and are empowered to improve the research environment.

### Blueprint for other AMCs (Johns Hopkins implementation)

- ***Phase 0 (align governance and scope).*** Convene privacy/compliance, IRB leadership, clinical informatics, research IT, and data engineering. Define the intended access model (controlled vs. open), allowable outputs/egress rules, a risk-tiered review rubric, and recruit a panel of independent (non-IRB) faculty reviewers with diverse perspectives and research ethics training/experience. Agree on the initial data modalities to include (structured only vs. structured + notes) and the minimum viable release that will be supported as an ongoing resource. Obtain IRB approval for the enclave.
- ***Phase 1 (build the enclave and release pipeline*).** Implement a secure analytics boundary with identity-based access, audit logging, and restricted egress. Build an automated, version-controlled pipeline that executes acquisition, transformation, deidentification, and validation. Treat each dataset release as a software artifact with change logs, issue tracking, and reproducible execution (as emphasized in MIMIC-IV Technical Validation).
- ***Phase 2 (publish “data records” and validation artifacts).*** Provide a stable, documented table architecture and data dictionary. Define and de-identify linkable identifiers (patient, encounter, provider) and document time handling (date shifting and any approved anchoring). Publish release-specific quality summaries (row counts, missingness shifts, mapping coverage, known issues) and, where applicable, CDM conformance reports (e.g., OMOP Data Quality Dashboard).
- ***Phase 3 (enable a user community).*** Establish onboarding, office hours/consultation, reusable cohort and feature-extraction templates, and an internal repository for derived tables and scripts tied to dataset versions (analogous to the MIMIC Code Repository concept). Track operational metrics (time-to-access, adoption) and use them to justify staffing for vocabulary maintenance, ETL operations, and user support. Importantly, a central group with key personnel and designated area owners gives the broader user base clear support channels and a single point of contact.

REACH also lowers technical barriers by providing a consistent analysis platform (Databricks) alongside OMOP/OHDSI software and standardized vocabularies. Researchers can use shared tooling (e.g., HADES packages and ATLAS) to define cohorts, apply portable phenotypes, and run reproducible analyses, enabling collaboration between clinical and technical teams and supporting future federated or network studies.^27–32^ Together, these components support rapid, reproducible EHR analytics across Johns Hopkins University schools - from exploratory cohort discovery to evidence generation and quality improvement - within a controlled, privacy-preserving environment.

## Limitations

Several limitations should be considered. First, REACH reflects care delivered within a single multi-hospital health system with shared workflows, which may limit generalizability to other settings. Moreover, EHR records are subject to typical challenges in observational data including missingness within existing data fields, completeness of potential sources of data (e.g. genomics), and biases in secondary use (e.g. measurement, selection, and survivor bias). Second, deidentification introduces constraints: rare-event records and selected sensitive note types are excluded to reduce re-identification risk. These exclusions protect privacy but may underrepresent rare diseases and behavioral health conditions and can bias analyses involving uncommon exposures or atypical presentations. Third, race and ethnicity in REACH derive from administrative registration records and may not capture how patients self-identify over time or across contexts. These fields support important research on health disparities but can oversimplify identity, particularly for individuals with multiracial or multicultural backgrounds. This limitation is common in EHR-derived datasets and should inform study design and interpretation.

Finally, temporal information is modified (e.g., date shifting), which preserves relative timing but can limit analyses requiring absolute dates or alignment to external events (e.g., policy changes).

## Future Directions

Planned enhancements to REACH include additional modalities and improved standardization. Near-term priorities include incorporating clinical imaging from the vendor-neutral archive (VNA) with structured imaging metadata to enable multimodal studies. Additional targets include pathology imaging data, continuous physiologic monitoring data, and genomics. In parallel, OMOP CDM coverage will expand where standard mappings exist (e.g., selected flowsheet content and EPISODE-related structures) to broaden the scope of standardized analyses.

We will also strengthen transparency and usability by standardizing and reporting data-quality metrics (e.g., expanded Data Quality Dashboard outputs), improving documentation and interactive summaries of dataset composition, and further streamlining onboarding and access management with consistent, auditable governance workflows.

## Conclusion

REACH is a Johns Hopkins University secure enclave that provides governed access to deidentified, longitudinal EHR data and scalable compute for reproducible observational analyses. The dataset is available in two complementary representations: PMAP-derived tables that preserve native EHR structure and an OMOP CDM instance that supports standardized, tool-enabled cohort definition and analysis. To support reproducibility, REACH users should cite the data resource DOI (https://doi.org/10.26144/dcma-ha86), the representation(s) used, and included deidentified modalities. Ongoing releases will extend modality coverage, expand mappings where standard vocabularies exist, and strengthen documentation and quality reporting.

## Acknowledgements

The authors thank the clinical informatics, data engineering, research information technology, privacy, compliance, and governance teams across Johns Hopkins that contributed to the development and ongoing operation of REACH.

## Competing Interests

The authors declare no conflicts of interest.

## Author Contributions

RBB and MD contributed to methodology, project administration, supervision, data analysis, and manuscript drafting and revision. SL, WYP, BW, BM, and SMK contributed to study planning, methodology, data analysis, and manuscript drafting and revision. SCR, GD, DH, VS, and SY contributed to manuscript writing and design. KBA, CGC, and SY served as the co-principal investigators and contributed to study conceptualization, methodology, supervision, project administration, and revision of the manuscript. All authors reviewed and approved the final manuscript.

## Funding

RBB, SL, JP, BW are supported by NLM/NIH T15LM013979. KBA is supported by NICHD/NIH U24HD113136 and CDC NU01DD202300012. CGC and SCR are supported by NCATS/NIH UM1TR004926. SY received support from NIH/NCI grants U01CA274631, U54CA274370, and P30CA006973.

## Data Availability

REACH is a controlled-access dataset available to investigators, trainees, and staff across Johns Hopkins University schools under institutional governance and IRB oversight. The dataset is not released to the general public and is not available to external researchers. Due to privacy, security, and contractual constraints, the authors are unable to provide direct dataset access to peer reviewers; evaluation and validation results are therefore reported at the program level in this manuscript.

## Notes

### Competing Interest Statement

The authors have declared no competing interest.

### Author Declarations

Creation of the REACH resource is governed under Johns Hopkins SOM IRB #IRB00345054.

