## Supplementary Material for "The Johns Hopkins Research Enclave for Analyzing Clinical Health Data (REACH): A Governed Electronic Health Record Resource for Reproducible Clinical Research"

**Supplementary Table 1: Encounter, patient prevalence and frequency by specialty type**

| **Specialty** | **Encounter Count** | **% of Total** | **Distinct Patients** | **Mean Encounters per Patient** |
| --- | --- | --- | --- | --- |
| Internal Medicine | 26,760,096 | 8.24 | 1,357,763 | 19.71 |
| Family Medicine | 24,744,681 | 7.62 | 515,365 | 48.01 |
| Radiology | 15,865,892 | 4.88 | 2,163,395 | 7.33 |
| Ophthalmology | 13,017,520 | 4.01 | 788,257 | 16.51 |
| Oncology | 11,289,130 | 3.48 | 292,562 | 38.59 |
| Cardiology | 11,002,766 | 3.39 | 646,100 | 17.03 |
| Pharmacy | 9,254,493 | 2.85 | 361,302 | 25.61 |
| Pediatrics | 8,369,142 | 2.58 | 321,139 | 26.06 |
| Obstetrics and Gynecology | 7,605,192 | 2.34 | 382,812 | 19.87 |
| Lab | 6,380,858 | 1.96 | 1,036,056 | 6.16 |
| Surgery | 5,266,259 | 1.62 | 799,471 | 6.59 |
| Home Health Services | 5,001,125 | 1.54 | 185,599 | 26.95 |
| Neurology | 4,625,117 | 1.42 | 389,120 | 11.89 |
| Psychiatry | 4,575,863 | 1.41 | 133,348 | 34.32 |
| Orthopedic Surgery | 4,517,587 | 1.39 | 451,603 | 10 |
| Gastroenterology | 4,066,348 | 1.25 | 334,301 | 12.16 |
| Otolaryngology | 4,017,206 | 1.24 | 472,816 | 8.5 |
| Emergency Medicine | 3,754,784 | 1.16 | 1,351,238 | 2.78 |
| Dermatology | 3,740,502 | 1.15 | 397,604 | 9.41 |
| Radiation Oncology | 3,299,976 | 1.02 | 93,614 | 35.25 |
| Physical Therapy | 2,844,543 | 0.88 | 174,791 | 16.27 |
| Endocrinology/Diabetes | 2,800,328 | 0.86 | 141,055 | 19.85 |
| Obstetrics | 2,582,722 | 0.8 | 296,142 | 8.72 |
| General Surgery | 2,474,054 | 0.76 | 297,331 | 8.32 |
| Urology | 2,429,935 | 0.75 | 315,575 | 7.7 |
| Rheumatology | 2,208,959 | 0.68 | 95,759 | 23.07 |
| Infectious Diseases | 2,122,520 | 0.65 | 90,584 | 23.43 |
| Pulmonology | 2,110,465 | 0.65 | 159,261 | 13.25 |
| Clinical Research | 1,841,643 | 0.57 | 847,675 | 2.17 |
| Pediatric Cardiology | 1,706,823 | 0.53 | 218,913 | 7.8 |
| Other Specialty * | 44,454,966 | 13.69 | 6,936,813 | 9.84 |
| Other Encounter ** | 80,064,196 | 24.65 | 8,140,293 | 6.41 |

*Other Specialty indicates specialties not in the top 30 by frequency
**Other Encounter indicates encounters without indicating specialty (e.g. history, documentation)
